# Does Nucleus Basalis–Network Functional Connectivity Explain Cognition in Parkinson’s Disease Beyond Structural and Free-Water Imaging?

**DOI:** 10.64898/2026.11.28.26369194

**Authors:** Ahmed Negida, Ananna Zaman, Kathryn A. Wyman-Chick, Cameron Miller-Patterson, Brian D. Berman, Edward Ofori, Nicolaas I. Bohnen, Matthew J. Barrett

**Author notes:** <u>Correspondence to:</u> Name: Ahmed Negida, MD, PhD, Institution: Parkinson’s and Movement Disorders Center, Department of Neurology, Virginia Commonwealth University, Richmond, VA, Address: 417 N 11th St, Richmond, VA 23298, United States of America, Website: https://negidamd.github.io, X (formerly, Twitter): @NegidaMD.

## Abstract

**Background:** The nucleus basalis of Meynert (Ch4) supplies most cortical cholinergic innervation, including regions supporting attention and executive functions. Previous studies linked lower Ch4 gray-matter density (GMD) and higher free water (FW) to cognitive impairment in Parkinson’s disease (PD), but the added value of Ch4 functional connectivity (FC) remains unclear.

**Objectives:** To map Ch4 FC across PD cognitive groups and test whether FC adds to Ch4 GMD and FW in explaining differences in global cognition.

**Methods:** This cross-sectional study included 81 PD participants (37 with normal cognition, 34 with mild cognitive impairment, 10 with dementia); 16 healthy controls served as a descriptive reference. We averaged Ch4 seed-to-voxel FC within 12 brain networks. We tested FC trends across cognitive groups using linear regression with robust standard errors, adjusted for age, sex, and head motion. Models of FC and global cognition (one per network) were further adjusted for education, Ch4 GMD, and Ch4 FW.

**Results:** Ch4 FC with the salience, action-mode, and language networks was lower across the PD cognitive spectrum (q ≤ 0.034). Higher Ch4–salience FC was associated with better global cognition after adjustment for Ch4 GMD and FW (0.30 per SD; 95% CI 0.13 to 0.47; p < 0.001) and explained 9.2 percentage points more variance (R² 0.385 to 0.477; 9.5 points in cross-validation).

**Conclusions:** Ch4–salience FC complemented Ch4 GMD and FW in explaining global cognition. Combining Ch4 functional and structural MRI may better characterize cognitive impairment in PD than structure alone.

## Introduction

Cognitive impairment is a debilitating non-motor feature of Parkinson’s disease (PD) [1] contributing to major disability and caregiver and financial burdens [2, 3]. Degeneration of the cholinergic basal forebrain, particularly the nucleus basalis of Meynert, has been consistently linked to cognitive impairment in PD [4, 5]. The nucleus basalis of Meynert corresponds to cholinergic nucleus 4 (Ch4) of Mesulam nomenclature [6, 7] and provides widespread, topographically organized cholinergic projections to the neocortex [6, 8, 9]. Postmortem studies showed loss of Ch4 magnocellular neurons, particularly in PD dementia (PDD) [10, 11], and in vivo cholinergic imaging with positron emission tomography (PET) and single-photon emission computed tomography showed cortical denervation that is most extensive in PDD and correlates with the degree of cognitive impairment [12–16].

Ch4 lacks clear anatomic boundaries on T1-weighted MRI because the magnocellular cholinergic neurons of the basal forebrain do not form a discrete structure [17]. Histology-based stereotaxic probabilistic maps enabled the evaluation of Ch4 structural integrity on MRI [17, 18]. In PD, lower Ch4 volume and gray-matter density (GMD) correlate with cognitive impairment and can precede cognitive decline [19–23]; basal forebrain diffusion changes were also associated with cognition in nondemented PD [21]. Free-water (FW) imaging separates freely diffusing extracellular water from the tissue compartment [24]; higher FW, which may reflect tissue degeneration [25], was reported in the cholinergic basal forebrain of PD with cognitive impairment and along Ch4–cortical pathways in dementia with Lewy bodies [26, 27]. In a prior smaller sample of this cohort, we showed that GMD and FW of Ch4 but not the other basal forebrain cholinergic nuclei (Ch1–3) independently predicted MoCA score [28]. Ch4 GMD and FW capture only local Ch4 tissue properties, not Ch4 network connectivity.

Cholinergic modulation contributes to attention and cortical signal processing [29–31], motivating study of Ch4 resting-state functional connectivity (FC) with distributed networks. In healthy adults, basal forebrain subregions have distinct FC profiles [32, 33], and in PD, large-scale network dysfunction accompanies cognitive impairment [34–36]. A previous seed-based study found lower Ch4 connectivity with parietal cortex in 22 patients with PD and mild cognitive impairment (PD-MCI) than in 22 with normal cognition (PD-NC) [37].

The salience network, centered on the anterior insula and dorsal anterior cingulate cortex, detects behaviorally relevant events [38], making it a principal candidate for Ch4 FC analysis. In healthy adults, Ch4 couples preferentially with these hubs [39]; in a small PET study of dementia with Lewy bodies, cholinergic terminal loss included both hubs [40]; and cingulate and opercular cholinergic binding is associated with cognition in PD [41]. The atlas definition we used adds rostral prefrontal and supramarginal nodes to these two hubs, so it spans salience and cingulo-opercular regions [42]. Salience network dopaminergic dysfunction also accompanies memory impairment in PD, and salience–default mode coupling correlates with cognition in older adults and PD [43, 44]. Because cortical cholinergic innervation is regionally heterogeneous [45] and neurodegenerative diseases target large-scale networks [46, 47], we also hypothesized Ch4 FC changes in two networks that link action with cognition. The action-mode network (AMN; previously the cingulo-opercular network) borders and partly overlaps the salience network and supports goal-directed action and arousal, and the somato-cognitive action network (SCAN) alternates with motor cortex effector regions and links movement planning with arousal [48, 49].

It remains unclear how Ch4 FC differs across PD cognitive groups and whether it adds to Ch4 GMD and FW in explaining cognition. We therefore mapped Ch4 FC with these three networks and nine exploratory cerebral networks across PD cognitive groups and tested whether Ch4–salience FC correlates with Ch4 GMD and FW and is associated with global cognition after adjustment for Ch4 GMD and FW.

## Methods

### Participants and eligibility criteria

This cross-sectional single-center study included 97 participants recruited at the Parkinson’s and Movement Disorders Center, Virginia Commonwealth University: 16 healthy controls (HC) and 81 participants with PD, of whom 37 had PD-NC, 34 PD-MCI, and 10 PDD (Supplementary Fig. S1). All participants with PD met diagnostic criteria for clinically established or clinically probable PD [50]. Exclusion criteria were prior neurosurgery, including deep brain stimulation, and other significant neurological disorders. This secondary analysis used clinical, neuropsychological, and MRI data from three research protocols (Supplementary Methods S1) approved by the Virginia Commonwealth University Institutional Review Board (HM20018905, HM20020012, and HM20026440); participants or their legally authorized representatives gave written informed consent. Our previous bimodal report also included 92 of these participants [28].

### Cognitive testing and categorization

All participants completed the Montreal Cognitive Assessment (MoCA) and neuropsychological assessment. Domains were executive function (Trail Making Test Part B, FAS phonemic fluency), memory (Hopkins Verbal Learning Test–Revised and Brief Visuospatial Memory Test–Revised delayed recall), language (Boston Naming Test, animal naming), attention (Digit Span Forward with Symbol Digit Modalities Test or Digit Vigilance), and visuospatial function (Judgment of Line Orientation). Domain scores averaged the recorded test z-scores, standardized against published norms adjusted for age and, where the norms allow, for education and sex, with higher values indicating better performance. Global cognition z-score was the unweighted mean of the cognitive domain z-scores; it was the primary outcome because cholinergic denervation in PD spans several domains [41]. We assessed motor severity in PD with the Movement Disorder Society (MDS)–Unified Parkinson’s Disease Rating Scale (MDS-UPDRS). Supplementary Methods S2 gives test norms, domain formulas, and impairment rules. Neuropsychological performance at least 1.5 SD below the normative mean defined impairment. PD-NC required MoCA ≥26 and impairment on no more than one test; among participants without dementia, PD-MCI required Level I (MoCA ≤25) or Level II neuropsychological criteria (impairment on at least two tests) [51]. Nine participants were PD-MCI by the MoCA alone. Of the 10 with PDD, nine had a clinical diagnosis based on MDS criteria [52]; one further participant met a score criterion for PDD (MoCA <21 and at least two impaired tests), and all 10 had impairment on at least two tests.

### MRI acquisition protocol

We acquired all images on the same 3T Philips scanner at the VCU Collaborative Advanced Research Imaging center: T1-weighted turbo field echo (1.0 mm isotropic), diffusion-weighted spin-echo echo-planar imaging (1.56 × 1.56 × 2.20 mm; 64 directions at b = 1000 s/mm²), and resting-state multiband gradient-echo echo-planar imaging (2.5 mm isotropic; TR 1625 ms; 369 volumes, 10 min; Supplementary Methods S3).

### Region of interest

All three measures used bilateral Ch4 from the Zaborszky probabilistic maps [17] available in the Julich-Brain atlas [18], but each modality’s pipeline sampled a different set of Ch4 voxels (Supplementary Methods S4).

### Ch4 gray-matter density and free water

We estimated Ch4 GMD with CAT12 as probability-weighted gray-matter density, normalized to total intracranial volume and multiplied by 1000 as described previously [28]. We estimated Ch4 FW, the freely diffusing water fraction of a two-compartment diffusion model [24], from the b = 0 and b = 1000 s/mm² images with a regularized bi-tensor model for single-shell data [24, 26, 53]. We expressed Ch4 GMD and FW as age- and sex-adjusted W-scores referenced to participants with PD-NC. Higher values indicate higher GMD or higher FW.

### Resting-state functional connectivity preprocessing

We processed resting-state fMRI data in CONN 25.b on SPM25 using the default volume-based MNI pipeline and confound set, without global signal regression [42, 54]. Because Ch4 is small and lies within a few millimeters of the ventricles and adjacent white matter, we extracted the Ch4 seed from unsmoothed volumes rather than after the default 8-mm smoothing and smoothed targets at 6 mm, to limit partial-volume contamination [55, 56]. Denoising regressed out six realignment parameters and their first-order temporal derivatives, one regressor per outlier volume, and white-matter and cerebrospinal-fluid noise components (anatomical CompCor) [54]. Because residual motion can still bias FC [57, 58], adjusted models also included each participant’s mean framewise displacement (FD).

### Target networks

We averaged the participant-level Fisher z-transformed Ch4 seed-to-voxel maps within 12 cerebral networks (Supplementary Fig. S2; Supplementary Methods S5). We treated salience, AMN, and SCAN as hypothesized networks and the other nine as exploratory: association (language, frontoparietal [FPN], default mode [DMN], and dorsal attention [DAN]) and sensorimotor (somatomotor and its hand, face, and foot subdivisions, and visual). Seven masks came from the CONN networks atlas [42] and five (AMN, SCAN, and the somatomotor subdivisions) from surface parcellations derived from precision functional mapping and shared by Evan M. Gordon (Supplementary Methods S5) [48, 49]. CONN labels its salience network “Salience / Cingulo-Opercular”; its seven nodes lie in the anterior cingulate cortex and the bilateral anterior insula, rostral prefrontal cortex, and supramarginal gyrus.

### Statistical analysis

We fitted regression models by ordinary least squares with HC3 heteroskedasticity-robust standard errors and two-sided tests. Adjusted models included age, sex, and mean FD; cognition models also included education because only some test norms adjust for education. The Benjamini–Hochberg procedure controlled the false discovery rate (FDR) across all 12 networks within each network-level analysis [59]. Linear regression examined connectivity trends across PD-NC, PD-MCI, and PDD, coded 0, 1, and 2; coefficients are connectivity differences in PD-sample standard deviations per group increment. All statistical models included only the 81 participants with PD; HC served only as a descriptive reference.

Because Ch4–salience FC, the primary hypothesized target, showed the strongest association with global cognition in the network screen (Supplementary Table S1), we examined it in further analytic models, including its seven atlas nodes. Partial correlations adjusted for age, sex, and mean FD tested its association with the Ch4 GMD and FW W-scores. Nested models entered age, sex, education, and mean FD, then GMD, FW, and Ch4–salience FC. R² increments therefore depend on this order, and their 95% confidence intervals came from 5,000 bootstrap resamples; we also fitted each measure alone and entered each last. To estimate the out-of-sample increment, we repeated 10-fold cross-validation 200 times, selecting the network within each training fold. Unstandardized coefficients (b) give the change in global-cognition z-score per 1-SD higher FC, and standardized coefficients (β) also standardize the other continuous variables. We repeated the joint model for each of the 12 networks with FDR correction.

Sensitivity analyses addressed three threats to the joint model: head motion (mean FD below 0.3 mm), disease severity (adding MDS-UPDRS part III), and recruitment cohort (adding cohort). For the group trends, we also added MDS-UPDRS part III or applied MDS Level II criteria alone (Supplementary Methods S6). Secondary analyses tested each Ch4 measure against individual cognitive domains, with FDR correction across the six outcomes.

## Results

### Participant characteristics

The 81 participants with PD had a median age of 69.3 years and a median of 17.0 years of education, and 33 (40.7%) were female (Table 1). Age, sex, education, and mean FD did not differ significantly across the three PD groups. In the descriptive maps (Fig. 1), Ch4 FC was positive with the insula, opercula, anterior cingulate cortex, supplementary motor area, hippocampus, amygdala, thalamus, and striatum and negative with the superior parietal and occipital cortices; network means were highest for the AMN and salience network (Fisher z 0.074 and 0.071 in PD).

**Figure 1.**
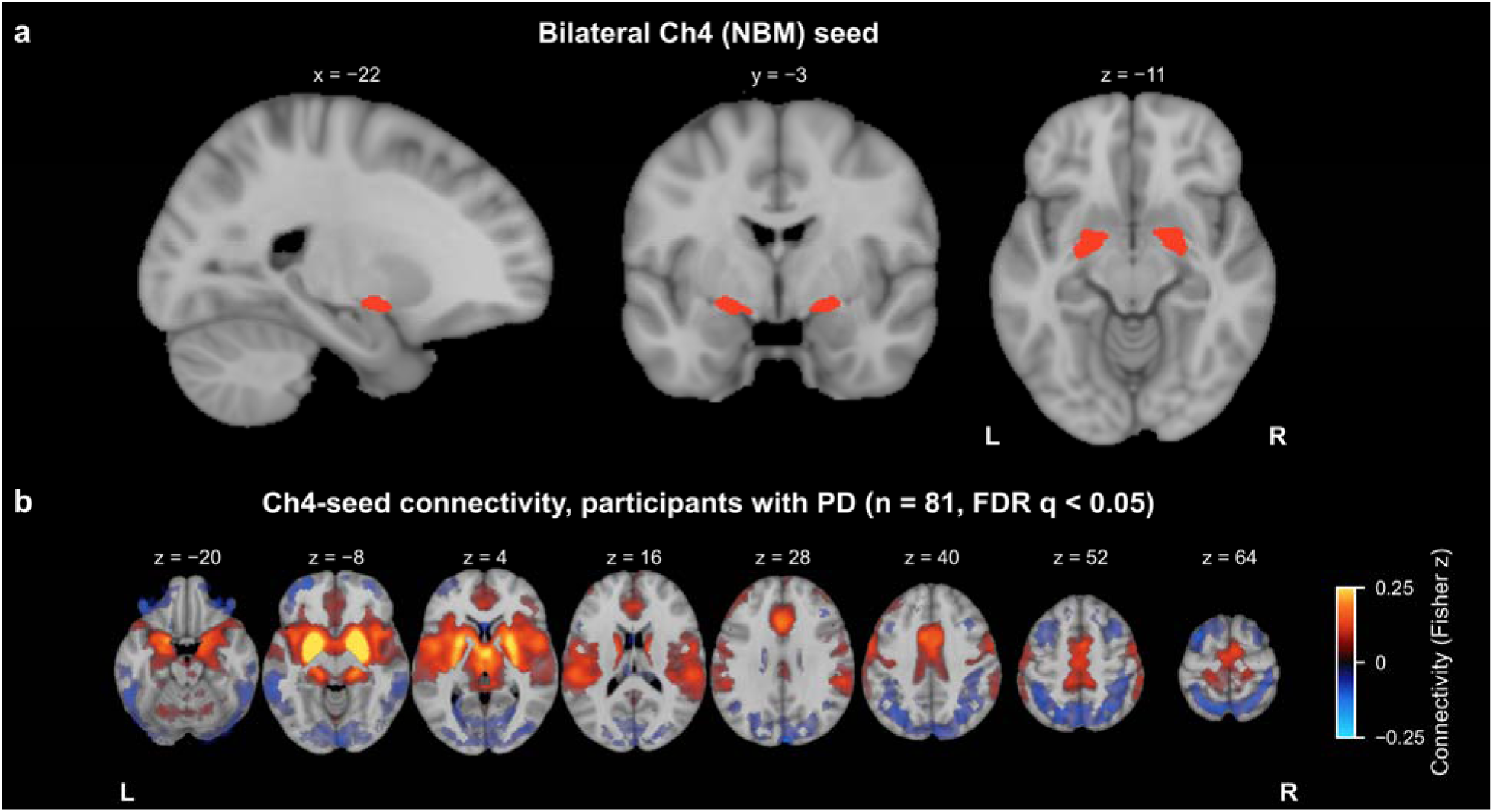
Ch4 seed and mean Ch4 functional connectivity. (a) Bilateral Ch4 probability map (Zaborszky maps, Julich-Brain atlas) shown above 0.25 on the MNI152 template; the seed used all voxels, weighted by probability. (b) Mean Ch4 seed-to-voxel connectivity in 81 participants with PD, shown where a one-sample t test met FDR q < 0.05. Red, positive; blue, negative. Gray matter and subcortical structures only. MNI coordinates in mm; L, left; R, right.

**Table 1.** Participant characteristics by cognitive group.

| **Characteristic** | **HC<br>(n = 16)** | **PD-NC<br>(n = 37)** | **PD-MCI<br>(n = 34)** | **PDD<br>(n = 10)** | **p value, PD groups** |
|---|---|---|---|---|---|
| Female, n (%) | 10 (62.5) | 19 (51.4) | 11 (32.4) | 3 (30.0) | 0.209 |
| Age, years | 67.0 [60.3, 72.8] | 68.9 [65.8, 71.1] | 69.7 [66.9, 73.6] | 74.5 [69.0, 75.8] | 0.125 |
| Education, years | 16.0 [15.8, 18.0] | 17.0 [16.0, 18.0] | 16.0 [15.3, 18.0] | 18.0 [15.5, 18.0] | 0.933 |
| MoCA total | 29.0 [27.0, 29.0] | 28.0 [26.0, 29.0] | 25.0 [23.0, 26.8] | 18.5 [16.5, 19.8] | <0.001 |
| Global cognition, mean domain z-score | 0.62 [0.39, 0.74] | 0.27 [0.03, 0.61] | −0.53 [−0.77, −0.14] | −2.19 [−2.54, −1.95] | <0.001 |
| MDS-UPDRS part III | Not assessed | 24.0 [20.0, 38.0] | 33.5 [23.3, 39.8] | 46.5 [40.3, 58.0] | <0.001 |
| Ch4 GMD, TIV-normalized × 1000 | 53.7 [50.3, 55.2] | 52.0 [48.9, 53.5] | 49.4 [47.0, 50.7] | 43.8 [40.6, 44.8] | <0.001 |
| Ch4 FW | 0.442 [0.426, 0.473] | 0.469 [0.445, 0.486] | 0.498 [0.474, 0.547] | 0.583 [0.547, 0.601] | <0.001 |
| Ch4 GMD W-score (higher = greater density) | 0.26 [−0.12, 0.98] | −0.20 [−0.64, 0.71] | −0.29 [−0.91, 0.08] | −1.63 [−2.35, −1.38] | <0.001 |
| Ch4 FW W-score (higher = more free water) | −0.46 [−0.85, 0.01] | −0.09 [−0.63, 0.50] | 0.68 [0.27, 2.04] | 2.70 [1.65, 3.30] | <0.001 |
| Ch4–salience connectivity, Fisher z | 0.118 [0.091, 0.151] | 0.101 [0.031, 0.166] | 0.073 [0.015, 0.119] | −0.016 [−0.050, 0.017] | 0.002 |
| Mean FD, mm | 0.288 [0.177, 0.333] | 0.261 [0.202, 0.390] | 0.269 [0.221, 0.352] | 0.252 [0.215, 0.371] | 0.817 |
| Valid volumes, % | 99.5 [98.8, 100.0] | 98.9 [96.2, 100.0] | 98.9 [96.5, 100.0] | 97.7 [96.4, 99.1] | 0.517 |

*Values are median [interquartile range] or n (%). p values compare the three PD groups (Kruskal–Wallis tests; permutation test for sex) and are not adjusted for multiple comparisons. HC are shown for description only. GMD is normalized to total intracranial volume (× 1000). W-scores are age- and sex-adjusted deviations from PD-NC; higher values indicate higher GMD or more free water. Global cognition is the mean of available domain z-scores (four domains in two participants). HC, healthy controls; PD-NC, PD with normal cognition; PD-MCI, PD with mild cognitive impairment; PDD, PD dementia; FD, framewise displacement; GMD, gray-matter density; FW, free water; MoCA, Montreal Cognitive Assessment; MDS-UPDRS, Movement Disorder Society–Unified Parkinson’s Disease Rating Scale; TIV, total intracranial volume.*

### Connectivity across PD cognitive groups

Ch4 FC was lower across PD cognitive groups in 3 of the 12 networks after FDR correction: salience (−0.590 SD per group increment, q = 0.001), AMN (−0.661, q < 0.001), and the exploratory language network (−0.454, q = 0.034; Fig. 2; Supplementary Table S1). No other network met the corrected threshold, including SCAN (−0.371, q = 0.054; Supplementary Fig. S3). Higher Ch4 FC with the salience, AMN, and language networks was associated with better global cognition after adjustment for age, sex, education, and motion (salience β = 0.48, 95% CI [0.28, 0.68]).

**Figure 2.**
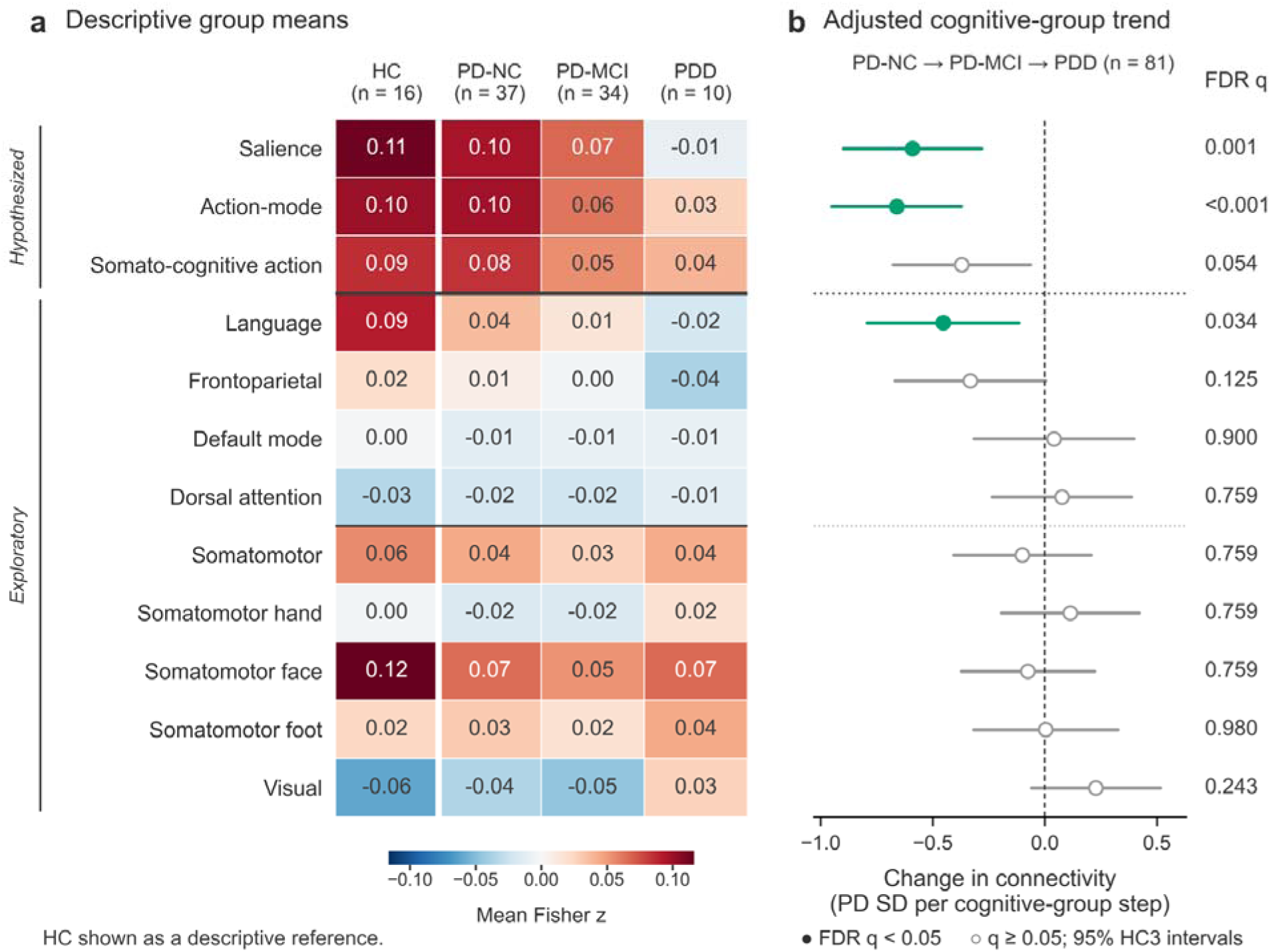
Ch4 FC across cognitive groups. (a) Unadjusted mean Fisher z connectivity by group; healthy controls (HC) are shown for reference only. (b) Adjusted change in connectivity per PD cognitive-group step (PD-NC = 0, PD-MCI = 1, PDD = 2), in PD-sample SD with 95% HC3 robust CIs, from models in 81 participants with PD adjusted for age, sex, and mean framewise displacement. Filled teal points, FDR q < 0.05 across 12 networks. Hypothesized networks (salience, action-mode, somato-cognitive action) are shown above the exploratory networks (association, then sensorimotor). PD-NC, PD with normal cognition; PD-MCI, PD with mild cognitive impairment; PDD, PD dementia.

### Ch4–salience FC and global cognition

Entered in a fixed order after demographics, education, and motion, the Ch4 GMD W-score, Ch4 FW, and Ch4–salience FC increased in-sample explained variance in global cognition by 25.1, 7.4, and 9.2 percentage points, respectively; adding FC raised R² from 0.385 to 0.477 (increment 95% bootstrap CI [2.0, 18.8]; Fig. 3a). In cross-validation, adding Ch4 FC raised out-of-sample R² by a median of 9.5 percentage points (95% range 5.8 to 12.2), and the salience network was selected in 99.6% of folds. The FC coefficient was b = 0.30 (95% CI [0.13, 0.47], p < 0.001). The unadjusted association was b = 0.44 (95% HC3 CI [0.25, 0.63], p < 0.001). Alone, FC explained as much variance as FW and less than GMD (22.0, 22.2, and 25.1 percentage points beyond covariates); entered last, it added the most (9.2, vs 8.0 for GMD and 3.7 for FW). Cross-validated R² was 0.15 with FC alone, 0.24 with GMD and FW, and 0.34 with all three.

**Figure 3.**
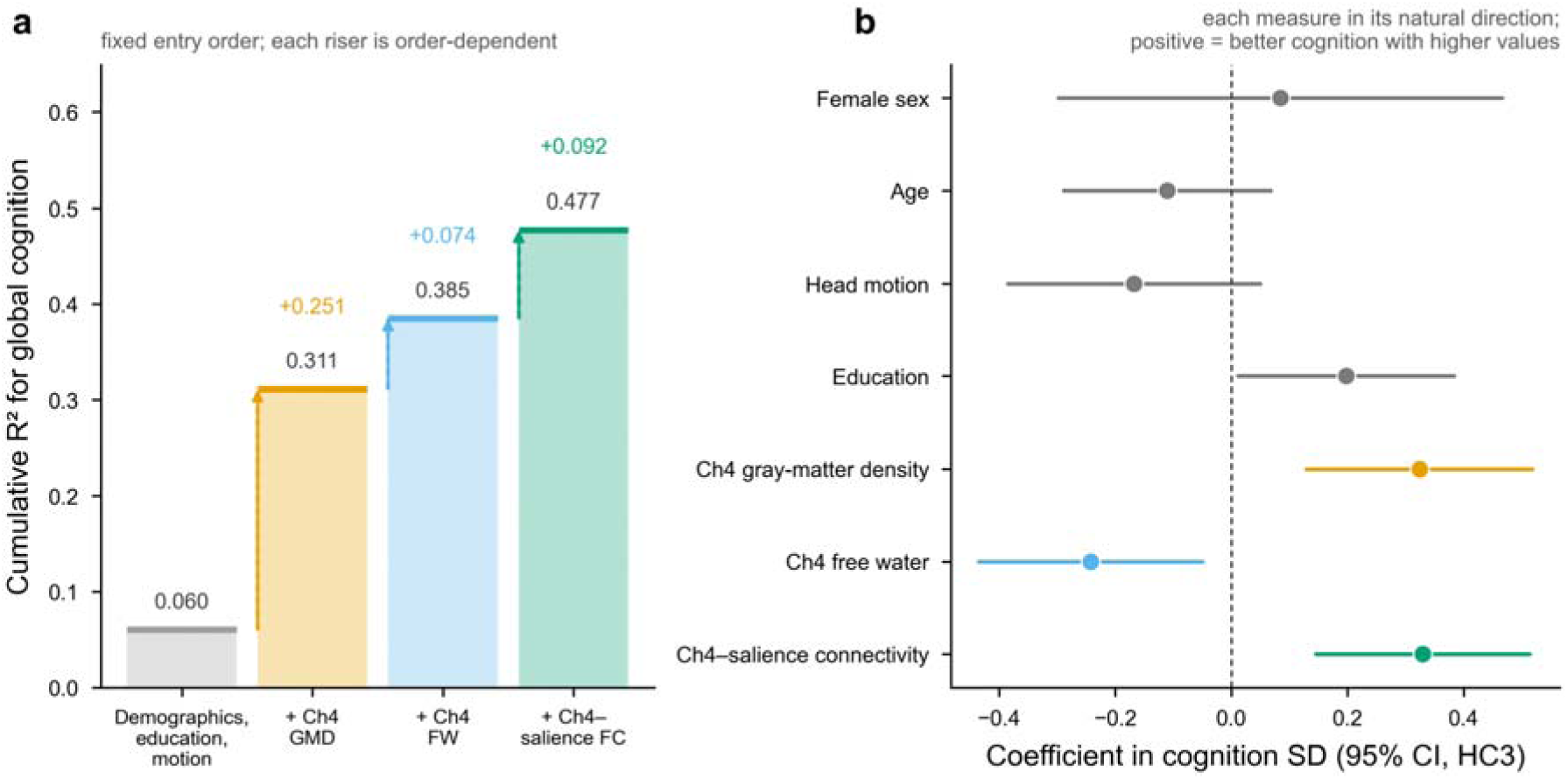
Ch4 measures and global cognition in 81 participants with PD. (a) Cumulative R² as predictors are added in a fixed order; increments depend on that order. (b) Coefficients with 95% HC3 robust CIs from the joint model, with continuous variables standardized. Positive values indicate better cognition with higher values; the sex coefficient compares women with men. GMD, gray-matter density; FW, free water; FC, functional connectivity.

All three Ch4 measures were associated with global cognition in the joint model: GMD W-score β = 0.32, FW W-score β = −0.24, and Ch4–salience FC β = 0.33 (95% CI [0.15, 0.51], p < 0.001; Fig. 3b). In separate joint models, the FC coefficient met the corrected threshold only for salience (b = 0.30, q = 0.005); AMN (b = 0.22), FPN (b = 0.21), and language (b = 0.19) were nominally associated (each q = 0.065; Supplementary Table S1). Because FC values from one seed are correlated across networks (salience–AMN r = 0.81), these comparisons do not establish network specificity.

### Structure–function relationships

After adjustment for age, sex, and motion, Ch4–salience FC correlated positively with the GMD W-score (r = 0.24, 95% CI [0.02, 0.44], p = 0.036; Fig. 4) and inversely with FW (r = −0.31, 95% CI [−0.49, −0.09], p = 0.006). GMD and FW W-scores correlated more strongly with each other (r = −0.46, 95% CI [−0.62, −0.27], p < 0.001).

**Figure 4.**
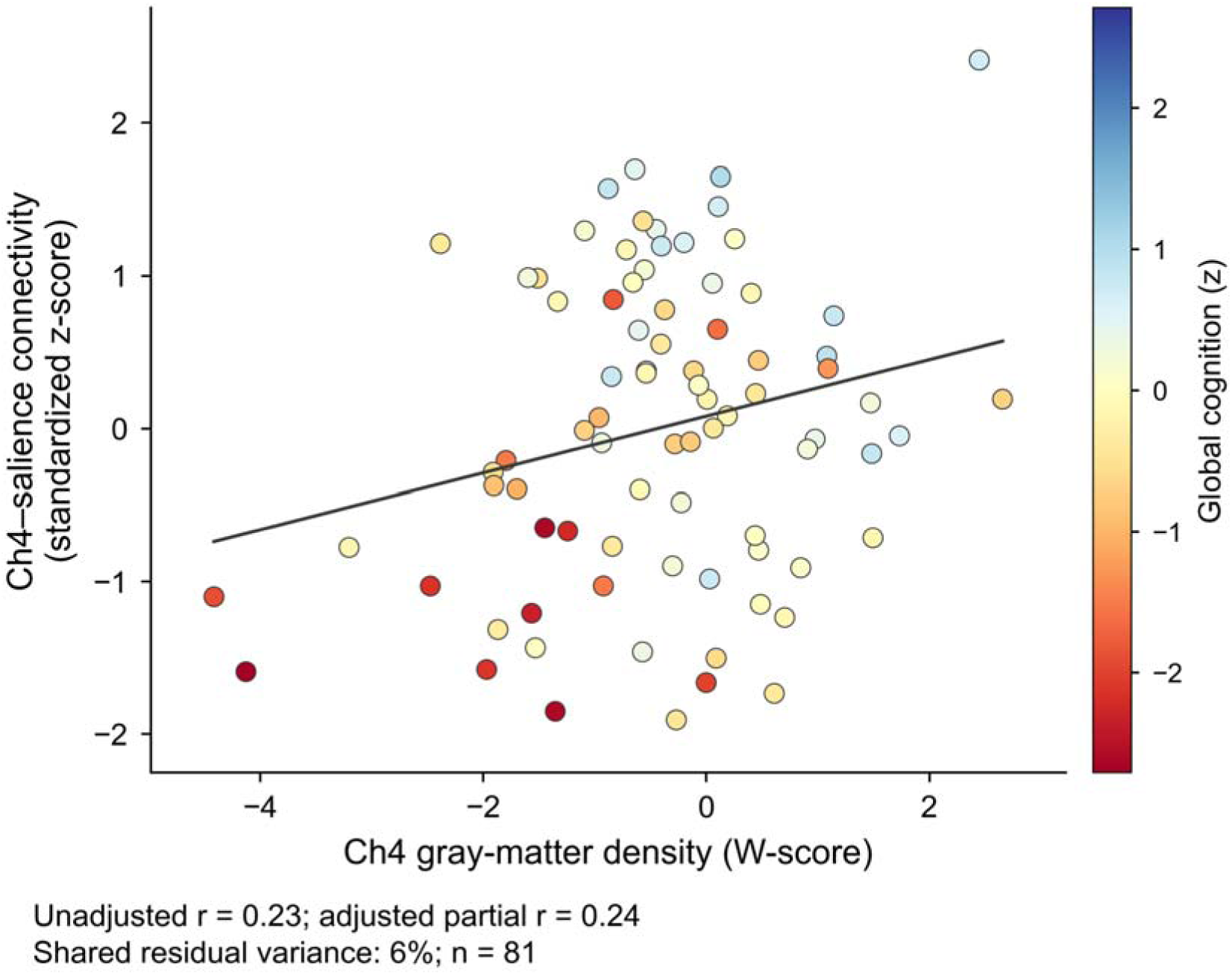
Ch4 gray-matter density W-score versus Ch4–salience connectivity in 81 participants with PD, colored by global cognition. The line is the unadjusted linear fit.

### Secondary and sensitivity analyses

With all three Ch4 measures in the model, Ch4–salience FC was associated with memory, executive function, attention, and language after correction, while the GMD W-score was associated with memory, executive function, and language, and the FW W-score with executive function, attention, and language (Supplementary Table S2). Ch4 FC with all seven salience nodes declined across cognitive groups; in the joint model, only the anterior cingulate and rostral prefrontal nodes met the corrected threshold (Supplementary Table S3).

The Ch4 FC coefficient changed little in the 49 participants with mean FD below 0.3 mm (b = 0.26, 95% CI [0.06, 0.46], p = 0.009), with MDS-UPDRS part III added (b = 0.24, 95% CI [0.07, 0.41], p = 0.006), or with study cohort added (b = 0.29, 95% CI [0.12, 0.46], p < 0.001). The salience, AMN, and language group trends remained significant after adding MDS-UPDRS part III (q ≤ 0.038) and under Level II classification (q ≤ 0.049).

## Discussion

This multimodal imaging study showed reduced Ch4 FC with the salience, AMN, and language networks across PD cognitive groups. Ch4 FC with the salience network remained significantly associated with global cognition after accounting for structural (Ch4 GMD) and diffusion (Ch4 FW) MRI measures, adding 9.2 percentage points of explained variance.

A previous fMRI study found lower Ch4 FC with the parietal cortex in PD-MCI [37]. Our study extends this investigation across the PD cognitive groups, including PDD, but is not a direct anatomical replication. In our study, Ch4 FC with the cortex was strongest with the insula, opercula, and anterior cingulate cortex, hubs of the salience and cingulo-opercular regions with which Ch4 preferentially couples in healthy adults [39], where cholinergic denervation occurs in dementia with Lewy bodies [40], and where cholinergic binding is associated with cognition in PD [41]. Disrupted Ch4–salience FC may therefore be a functional counterpart of cortical cholinergic denervation, although resting-state FC alone cannot establish cholinergic specificity.

The correlation between Ch4–salience and Ch4–AMN FC limits their separation; shared anatomy may contribute, because CONN [42] defines a single salience/cingulo-opercular network that includes AMN regions [49]. The masks overlap partly, with 37% of salience voxels inside the AMN mask and 22% of AMN voxels inside the salience mask. SCAN regions also connect strongly with the cingulo-opercular network [48], so the salience, AMN, and SCAN masks are not anatomically independent targets. Positive Ch4 FC also extended to the hippocampus, amygdala, striatum, and thalamus (Fig. 1b); adjacent-region FC may partly reflect seed proximity. In nondemented PD, cholinergic binding correlates of memory, executive, and attention performance overlapped in the cingulate cortex, insula and operculum, hippocampal region, and visual thalamus [41]. The salience association in our study may therefore reflect a broader cingulo-opercular and (para)limbic pattern.

Structural and functional MRI measures of Ch4 correlated modestly but were not redundant; lower Ch4–salience FC correlated with lower GMD (structural integrity) and higher FW (microstructural integrity), and FC shared only about 6% of its residual variance with GMD. Cross-sectional data cannot show whether these signatures capture different stages of cholinergic degeneration process. As in prior studies, Ch4–salience FC was associated with several cognitive domains; salience network dopaminergic changes correlate with memory impairment in PD, and salience–default mode coupling correlates with cognition in older adults and people with PD [43, 44]. The correlated outcomes and absence of direct between-domain comparisons limit claims about cognitive specificity.

Ch4 FC complemented Ch4 GMD and FW, adding the largest unique share of explained variance. Basal forebrain imaging studies that already acquire resting-state fMRI could add Ch4 FC at no extra scan time. Ch4 FC is still a research correlate of cognition, not a validated biomarker for clinical use. We previously found that PD-MCI patients with MRI evidence of Ch4 degeneration reached cognitive milestones faster and may form a distinct subtype [60]; if FC adds prognostic information, a combined structural, microstructural, and network profile could help stratify patients for cholinergic therapy trials [61] or Ch4 deep brain stimulation [62]. A next step in this direction would be a longitudinal study of PD-NC patients pairing baseline Ch4–salience FC with vesicular acetylcholine transporter PET [41], to test whether lower coupling predicts conversion to PD-MCI or PDD after accounting for Ch4 GMD and FW; repeated scans should establish Ch4 FC test-retest reliability [63].

This study has some limitations. First, the cross-sectional design precludes causal or temporal inference. Cross-validation with within-fold network selection reduces, but does not remove, the concern that network selection and the joint model used the same sample; an independent cohort must confirm the association. Second, the dementia group was small (n = 10), and the 16 HC were too few to analyze. Third, we derived cognitive groups partly from the outcome tests, so the group-trend and cognition analyses are not independent. Fourth, a small Ch4 seed could add noise and attenuate connectivity, and uneven target reliability, susceptibility-related signal loss, and averaging voxels without data as zero could distort the network pattern (Supplementary Methods S5). Motion adjustment and the lower-motion subset reduce, but do not eliminate, concern about residual motion. Fifth, levodopa equivalent dose, medication state at the scan, disease duration, and Hoehn and Yahr stage were not recorded for all patients and were not analyzed; dopaminergic medication can alter network connectivity, but associations persisted after adjusting for motor severity. Sixth, this is a highly educated cohort (median 17.0 years) which limits its generalizability; education, a proxy for cognitive reserve, is associated with cognitive performance in PD [64], but we did not measure reserve. Seventh, we did not assess vigilance or neurovascular effects, and no cholinergic molecular imaging was available. Finally, the FW bi-tensor model has the limitations of single-shell estimation [53].

In conclusion, Ch4 FC with the salience and action-mode networks was lower across PD cognitive groups. Ch4–salience FC correlated modestly with Ch4 GMD and FW and complemented them in explaining global cognition. These findings support longitudinal evaluation of Ch4–salience FC as a complementary imaging correlate of cognition in PD.

## Declarations

### Ethics approval and consent

The Virginia Commonwealth University Institutional Review Board approved all study procedures under protocols HM20018905, HM20020012 and HM20026440. All participants or, when applicable, their legally authorized representatives gave written informed consent.

## Acknowledgements

We thank the participants and their families for their contributions to this research, and the staff of the Virginia Commonwealth University Parkinson’s and Movement Disorders Center for their assistance with data collection. We thank Evan M. Gordon, PhD (Mallinckrodt Institute of Radiology, Washington University School of Medicine, St. Louis) for sharing the volumetric masks of the somato-cognitive action and action-mode networks.

## Authors’ roles

Conception and design of the study: A.N., M.J.B. Acquisition of data: A.N., A.Z., K.A.W.-C., C.M.-P., B.D.B., M.J.B. Image processing and analysis: A.N. Statistical analysis: A.N. Drafting of the manuscript: A.N. Critical revision of the manuscript for intellectual content: all authors. Supervision: M.J.B. A.N. takes responsibility for the integrity of the data and the accuracy of the data analysis.

## Data availability

De-identified imaging and cognitive data supporting the findings of this study are available from the corresponding author upon request and approval by the Virginia Commonwealth University Institutional Review Board, subject to a data sharing agreement.

## Code availability

Scripts for MRI preprocessing and the analysis code that reproduces the statistical results and figures from participant-level values are available from the corresponding author on request.

